# Sociodemographic phenotypes of colorectal cancer deaths in Brazil identified by unsupervised machine learning, with projections of mortality to 2030: a nationwide study

**DOI:** 10.64898/2026.12.10.26370199

**Authors:** Rita de Cássia Costamilan, Vandréa Carla de Souza, Luciano da Silva Selistre

## Abstract

Colorectal cancer mortality is rising in Brazil, yet deaths are typically analysed one variable at a time. We aimed to explore sociodemographic and anatomical profiles (phenotypes) of colorectal cancer deaths using unsupervised machine learning, describe changes in their composition over time, and project annual deaths to 2030. We analysed all colorectal cancer deaths (ICD-10 C18–C20) with known age recorded in the Brazilian Mortality Information System from 2010 to 2025. Deaths were clustered with the k-prototypes algorithm using age, sex, race/skin colour, schooling, region, and anatomical site. Cluster stability was assessed with the adjusted Rand index (ARI) across 20 subsamples, temporal changes with multinomial logistic regression, and separability with a random forest classifier; annual deaths were projected with an automatically selected ARIMA model. Among 299,101 deaths (median age 69 years, IQR 59–78; 150,515 [50.3%] women), the tumour site was the colon in 193,690 (64.8%), the rectum in 82,401 (27.5%), and the rectosigmoid junction in 23,010 (7.7%). Annual deaths doubled from 13,070 in 2010 to 26,377 in 2025. The four-cluster solution comprised older men with rectal cancer (median 71 years; 81.7% men; 77.1% rectal tumours), younger adults, mostly women (median 52 years; 77.5% women; 42.0% younger than 50), older women (median 79 years; 86.4% women), and men with colon cancer (median 66 years; 88.0% men; 84.1% colon tumours). Stability was low (mean ARI 0.31; range 0.16–0.50), and mean silhouette widths were 0.08–0.12. The share of older men with rectal cancer increased over time (OR per year 1.017, 95% CI 1.014–1.019, versus younger adults). An ARIMA(0,1,0) model with drift (MAPE 1.97%) projected 30,813 deaths (95% PI 27,897–33,728) in 2030. Colorectal cancer deaths in Brazil are increasing steadily. The profiles are useful descriptive summaries, but they were not stable and should be regarded as exploratory.

## Introduction

Colorectal cancer is the third most commonly diagnosed cancer and the second leading cause of cancer death worldwide [1]. Its incidence and mortality rise as countries go through demographic and nutritional transition, and most middle-income countries have not yet seen the declines in mortality brought about by organised screening in high-income countries [2]. In Brazil, an estimated 53,810 new cases of colorectal cancer are expected each year in 2026– 28, making it the third most frequent cancer in both sexes, excluding non-melanoma skin cancer [3]. Mortality has been increasing for decades [4,5] and differs by region and racial group [6].

Colorectal cancer is not a single entity. Tumours of the colon and rectum differ in their age and sex distribution, risk factors, diagnostic pathways, and treatment. Rectal cancer requires radiotherapy and complex surgery that are concentrated in a small number of centres [7,8]. Incidence among adults younger than 50 years has also been rising in many countries [9]. Studies of colorectal cancer mortality in Brazil have mostly described these characteristics one at a time, by sex, age group, region, or race [4–6]. In practice, the variables are interrelated. Age, sex, schooling, region, and tumour site combine in ways that univariate tables do not show, and these combinations matter for planning services.

Unsupervised machine learning can identify groups of observations with similar combinations of characteristics without assuming them in advance. The k-prototypes algorithm extends k-means to data that mix continuous and categorical variables [10] and is suitable for the variables recorded on death certificates. Short-term projections of the number of deaths, in turn, help health services plan capacity.

We aimed to explore phenotypes of colorectal cancer deaths in Brazil between 2010 and 2025, to assess their stability, to describe how their composition changed over time, and to project the annual number of deaths to 2030.

## Materials and methods

### Study design and data source

We did a nationwide, population-based study of all deaths from colorectal cancer recorded in the Brazilian Mortality Information System (SIM) between 1 January 2010 and 31 December 2025. SIM compiles all death certificates issued in Brazil. Annual microdata files were downloaded from the Department of Informatics of the Brazilian Unified Health System (DATASUS) with the microdatasus package for R [11] between 1 October 2026 and 30 October 2026. Data for 2025 were provisional at the time of the analysis. All records were fully anonymised prior to download, and the authors had no access to any information that could identify individual participants during or after data collection. The study is reported according to the RECORD statement [12] (S1 Checklist).

### Participants and variables

We included deaths of residents of Brazil whose underlying cause was coded as malignant neoplasm of the colon (C18), rectosigmoid junction (C19), or rectum (C20) in the International Classification of Diseases, tenth revision (ICD-10). Deaths with unknown age were excluded. The following variables were taken from the death certificate: age in completed years; sex; race or skin colour (White, Black, Asian, mixed race [*parda*], or Indigenous, as defined by the Brazilian Institute of Geography and Statistics); years of schooling (none, 1–3, 4–7, 8–11, or ≥12); region of residence (North, Northeast, Southeast, South, or Centre-West); and anatomical site (C18, C19, or C20). Missing values for sex, race, and schooling were kept as a separate “unknown” category. The death certificate also has a field indicating whether surgery was performed, but it was missing in about 95% of records and was not analysed.

### Phenotype identification

We used the k-prototypes algorithm [10], implemented in the clustMixType package for R [13]. The algorithm minimises the sum of distances between each death and the prototype of its cluster. For the continuous variable (age), the distance is the squared Euclidean distance, and for categorical variables, it is the number of mismatches, weighted by a parameter λ that balances the two parts. Age was entered in years, without standardisation, and λ was estimated from the data as the ratio of the average variance of the continuous variables to the average concordance of the categorical variables (λ = 338.0339). Prototypes are updated as the mean (continuous) or mode (categorical) of each cluster until no reassignment reduces the total cost. The final model was fitted to all deaths with five random starts (random seed 42), keeping the solution with the lowest cost. To choose the number of clusters, we fitted solutions with k = 2 to 8 to a random sample of 20,000 deaths, with λ fixed at the value of the final model, and compared the reduction in total within-cluster cost (elbow criterion) and the mean silhouette width, computed with the Gower distance in a subsample of 3,000 deaths. We chose k = 4 on the basis of the elbow of the cost curve and the interpretability of the profiles. To assess stability, we refitted the four-cluster model in 20 random subsamples of 20,000 deaths and compared each partition with the partition of the same deaths in the final model using the adjusted Rand index (ARI) [14], which equals 1 for identical partitions and is close to 0 for agreement no better than chance.

### Change in phenotype composition over time

To describe how the composition of the phenotypes changed over time, we fitted a multinomial logistic regression with phenotype as the outcome (reference: phenotype 2) and calendar year (continuous), region, and sex as explanatory variables [15]. Because sex and region were also used to build the phenotypes, their coefficients describe the construction of the clusters rather than independent associations. We therefore interpret only the coefficient for calendar year, which was not a clustering input. To describe the anatomical site of each phenotype, we fitted a second multinomial model with site as the outcome (reference: colon) and phenotype (reference: phenotype 2), region, and calendar year as explanatory variables. Because site was also a clustering input, these odds ratios are descriptive. The full models are reported in S1 and S2 Tables.

### Separability of the phenotypes

To assess how well the phenotypes could be distinguished with routinely recorded variables, we trained a random forest classifier [16] with 500 trees and two candidate variables at each split. The outcome was phenotype, and the predictors were age, sex, race or skin colour, region, and anatomical site. Schooling was not included. We used a random sample of 200,000 deaths, split at random into training (70%) and test (30%) sets. We report the out-of-bag accuracy in the training set; the sensitivity, specificity, precision, F1 score, and balanced accuracy of each phenotype in the test set; and the importance of each predictor (mean decrease in the Gini index). Because the predictors were also used to build the phenotypes, this analysis measures how well the groups are separated in these variables, not their stability or clinical validity.

### Trends and projection of the number of deaths

The annual numbers of deaths in 2010–25, overall and by anatomical site, were described with Poisson generalised additive models with a smooth function of calendar year (five basis functions). The annual number of deaths was then modelled with autoregressive integrated moving average (ARIMA) models. The orders were selected automatically with the Hyndman-Khandakar algorithm (auto.arima function), which combines unit root tests and the corrected Akaike information criterion [17]. Fit was assessed with the mean absolute percentage error (MAPE). We projected the number of deaths for 2026–30 with 80% and 95% prediction intervals.

### Statistical software

All analyses were done in R version 4.6.1 [18] with the packages microdatasus, tidyverse, tableone, clustMixType, cluster, mclust, mgcv, nnet [19], randomForest [20], and forecast [17]. Statistical significance was set at 5%. The aggregated data sets and the R analysis code are available at Zenodo (doi:10.5281/zenodo.24311960).

### Ethics statement

This study used exclusively publicly available, anonymised secondary data from the Brazilian Unified Health System (DATASUS). Under Resolution No. 510/2016 of the Brazilian National Health Council [21], Federal Law No. 12,527/2011, and Federal Law No. 14,874/2024, ethical review and informed consent were not required.

### Use of generative artificial intelligence tools

During the preparation of this work, the authors used Claude (Anthropic), an AI language model, to help develop parts of the R analysis code, to draft and edit the English text of the manuscript, and to transcribe results from the analysis output into the tables and format them. All analyses were run by the authors, and the figures were produced by the authors by running the analysis code. The authors checked every value in the text and tables against the output of the analysis code, reviewed and edited all text, and take full responsibility for the content of the publication.

## Results

Between 2010 and 2025, 299,101 deaths from colorectal cancer with known age were recorded in Brazil (Table 1). Median age at death was 69 years (IQR 59–78), and 150,515 (50.3%) deaths were in women. Most were in people classified as White (189,202; 63.3%) or mixed race (78,856; 26.4%). Schooling was unknown for 47,019 (15.7%) deaths, and 24,129 (8.1%) had no schooling. More than half of the deaths (163,428; 54.6%) occurred among residents of the Southeast. The annual number of deaths increased from 13,070 in 2010 to 26,377 in 2025 (Fig 1A).

**Fig 1.**
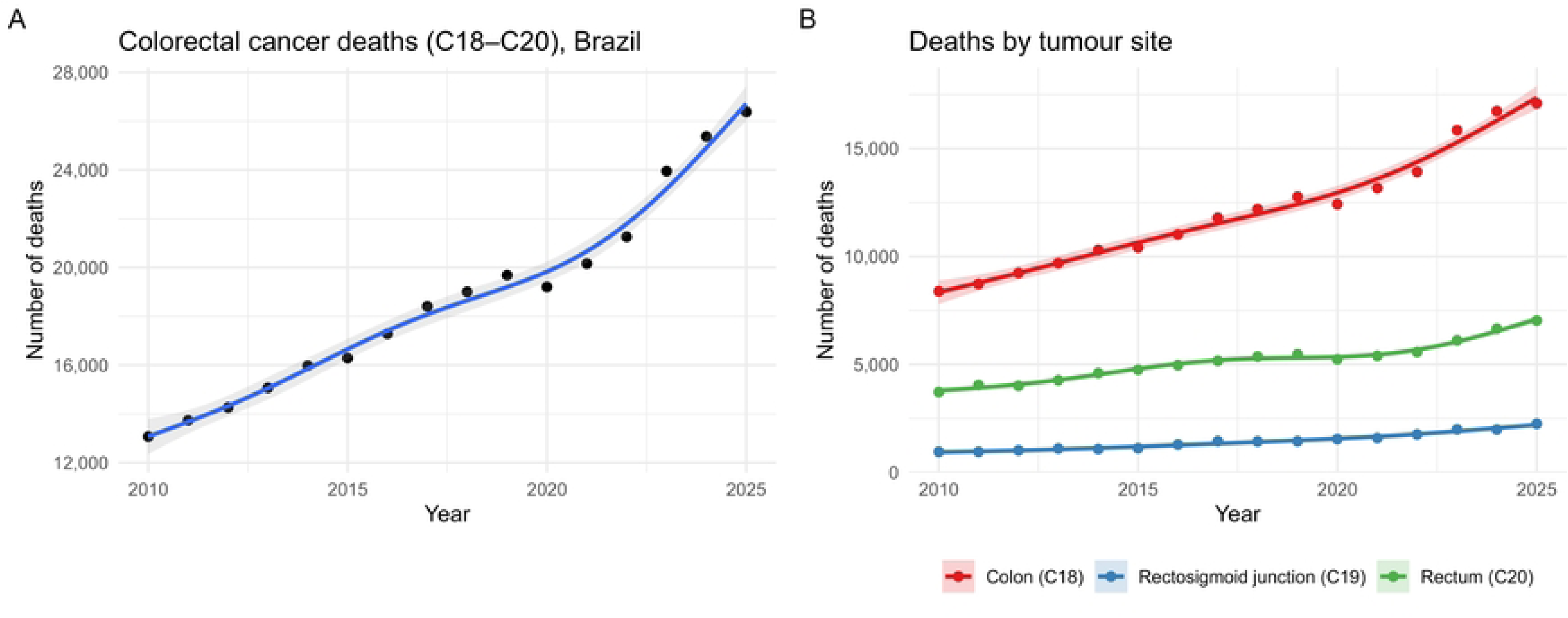
Annual number of colorectal cancer deaths in Brazil, 2010–2025. (A) All colorectal cancer deaths (ICD-10 C18–C20). (B) Deaths by tumour site. Points are observed counts; lines are Poisson generalised additive model fits, with shaded 95% confidence bands. Data for 2025 are provisional. Source: SIM/DATASUS.

**Table 1.** Characteristics of colorectal cancer deaths by anatomical site, Brazil, 2010–25.

|  | **All deaths (n=299,101)** |  | **Colon, C18 (n=193,690)** |  | **Rectosigmoid junction, C19 (n=23,010)** |  | **Rectum, C20 (n=82,401)** |  |
|  | **n** | **%** | **n** | **%** | **n** | **%** | **n** | **%** |
|---|---|---|---|---|---|---|---|---|
| Age (years), median | 69 |  | 69 |  | 68 |  | 67 |  |
| Age (years), IQR | 59–78 |  | 59–79 |  | 58–78 |  | 57–77 |  |
| **Sex** |  |  |  |  |  |  |  |  |
| Female | 150,515 | 50.3 | 100,139 | 51.7 | 11,436 | 49.7 | 38,940 | 47.3 |
| Male | 148,559 | 49.7 | 93,538 | 48.3 | 11,570 | 50.3 | 43,451 | 52.7 |
| Unknown | 27 | 0.0 | 13 | 0.0 | 4 | 0.0 | 10 | 0.0 |
| **Race or skin colour** |  |  |  |  |  |  |  |  |
| White | 189,202 | 63.3 | 126,423 | 65.3 | 13,928 | 60.5 | 48,851 | 59.3 |
| Mixed race (*parda*) | 78,856 | 26.4 | 47,564 | 24.6 | 6,691 | 29.1 | 24,601 | 29.9 |
| Black | 19,151 | 6.4 | 12,090 | 6.2 | 1,465 | 6.4 | 5,596 | 6.8 |
| Asian | 3,160 | 1.1 | 2,048 | 1.1 | 239 | 1.0 | 873 | 1.1 |
| Indigenous | 279 | 0.1 | 158 | 0.1 | 21 | 0.1 | 100 | 0.1 |
| Unknown | 8,453 | 2.8 | 5,407 | 2.8 | 666 | 2.9 | 2,380 | 2.9 |
| **Schooling** |  |  |  |  |  |  |  |  |
| None | 24,129 | 8.1 | 14,236 | 7.3 | 2,067 | 9.0 | 7,826 | 9.5 |
| 1–3 years | 61,598 | 20.6 | 39,065 | 20.2 | 4,725 | 20.5 | 17,808 | 21.6 |
| 4–7 years | 63,900 | 21.4 | 40,784 | 21.1 | 5,028 | 21.9 | 18,088 | 22.0 |
| 8–11 years | 67,338 | 22.5 | 44,151 | 22.8 | 5,098 | 22.2 | 18,089 | 22.0 |
| ≥12 years | 35,117 | 11.7 | 24,901 | 12.9 | 2,460 | 10.7 | 7,756 | 9.4 |
| Unknown | 47,019 | 15.7 | 30,553 | 15.8 | 3,632 | 15.8 | 12,834 | 15.6 |
| **Region of residence** |  |  |  |  |  |  |  |  |
| North | 9,779 | 3.3 | 5,173 | 2.7 | 869 | 3.8 | 3,737 | 4.5 |
| Northeast | 45,530 | 15.2 | 26,853 | 13.9 | 4,437 | 19.3 | 14,240 | 17.3 |
| Southeast | 163,428 | 54.6 | 107,413 | 55.5 | 12,485 | 54.3 | 43,530 | 52.8 |
| South | 60,138 | 20.1 | 41,228 | 21.3 | 3,688 | 16.0 | 15,222 | 18.5 |
| Centre-West | 20,226 | 6.8 | 13,023 | 6.7 | 1,531 | 6.7 | 5,672 | 6.9 |

Data are n and % or median and IQR. Differences between sites were significant for all variables (p<0.001). Data for 2025 are provisional. IQR = interquartile range. Source: Mortality Information System (SIM/DATASUS).

The tumour was located in the colon in 193,690 (64.8%) deaths, in the rectum in 82,401 (27.5%), and in the rectosigmoid junction in 23,010 (7.7%). Deaths from rectal cancer occurred at a younger median age than deaths from colon cancer (67 *vs* 69 years). A smaller proportion of them were in women (38,940 [47.3%] *vs* 100,139 [51.7%]), and a larger proportion were in people with no schooling (7,826 [9.5%] *vs* 14,236 [7.3%]) and in residents of the North and Northeast (17,977 [21.8%] *vs* 32,026 [16.5%]). The proportion of people with ≥12 years of schooling was highest among deaths from colon cancer (24,901; 12.9%). Annual deaths increased at all three sites: from 8,385 to 17,087 for the colon, from 3,724 to 7,036 for the rectum, and from 961 to 2,254 for the rectosigmoid junction (Fig 1B).

The k-prototypes algorithm identified four phenotypes (Table 2):

- **Phenotype 1, older men with rectal cancer** (59,667 deaths; 19.9%): median age 71 years (IQR 64–78), 81.7% men, and the only phenotype in which rectal tumours predominated (77.1%; colon 14.5%).
- **Phenotype 2, younger adults, mostly women** (65,111; 21.8%): the youngest phenotype (median 52 years, IQR 44–57; 42.0% younger than 50 years), with 77.5% women and mostly colon tumours (70.0%; rectum 22.1%).
- **Phenotype 3, older women** (91,729; 30.7%): the oldest phenotype (median 79 years, IQR 74–86; no deaths before 50 years), with 86.4% women, mostly colon tumours (76.4%), and 1–3 years as the most frequent schooling category.
- **Phenotype 4, men with colon cancer** (82,594; 27.6%): median age 66 years (IQR 60–72), 88.0% men, and the highest proportion of colon tumours (84.1%; rectum 8.8%).

**Table 2.** Characteristics of the four phenotypes of colorectal cancer deaths identified by k-prototypes clustering, Brazil, 2010–25.

|  | **Phenotype 1: older men, rectal cancer** | **Phenotype 2: younger adults, mostly women** | **Phenotype 3: older women** | **Phenotype 4: men, colon cancer** |
|---|---|---|---|---|
| Deaths, n | 59,667 | 65,111 | 91,729 | 82,594 |
| Deaths, % | 19.9 | 21.8 | 30.7 | 27.6 |
| Age (years), median | 71 | 52 | 79 | 66 |
| Age (years), IQR | 64–78 | 44–57 | 74–86 | 60–72 |
| Age <50 years, % | 2.7 | 42.0 | 0.0 | 4.0 |
| Male, % | 81.7 | 22.5 | 13.6 | 88.0 |
| Female, % | 18.3 | 77.5 | 86.4 | 12.0 |
| Colon (C18), % | 14.5 | 70.0 | 76.4 | 84.1 |
| Rectosigmoid junction (C19), % | 8.3 | 8.0 | 7.6 | 7.1 |
| Rectum (C20), % | 77.1 | 22.1 | 16.0 | 8.8 |
| Most frequent race or skin colour | White | White | White | White |
| Most frequent schooling | 8–11 years | 8–11 years | 1–3 years | 4–7 years |
| Most frequent region | Southeast | Southeast | Southeast | Southeast |

Percentages are column percentages within each phenotype. The most frequent categories are the prototypes (modes) of each cluster. Phenotype labels were assigned by the authors on the basis of the dominant characteristics. Mean adjusted Rand index across 20 subsamples: 0.31 (range 0.16–0.50). IQR = interquartile range. Source: SIM/DATASUS.

In all phenotypes, the most frequent race or skin colour was White and the most frequent region of residence was the Southeast. In the sample used to choose k, the total within-cluster cost fell by 8.9%, 7.3%, and 4.2% as k increased from 2 to 3, from 3 to 4, and from 4 to 5, and by 3.6–6.1% for larger values. Mean silhouette widths were low for all solutions (0.08– 0.12; 0.10 for k = 4). Agreement between the subsample partitions and the final partition was low (mean ARI 0.31; median 0.33; range 0.16–0.50) (S3 Table).

The composition of the phenotypes changed over time (Table 3). Relative to phenotype 2, the odds of a death belonging to phenotype 1 increased by 1.7% a year (odds ratio [OR] 1.017, 95% CI 1.014–1.019) and the odds of belonging to phenotype 4 by 1.1% a year (OR 1.011, 1.008–1.013), whereas the odds of belonging to phenotype 3 decreased slightly (OR 0.996, 0.993–0.998). In the descriptive model for anatomical site, phenotype 1 had much higher odds of rectal (OR 17.5, 95% CI 17.0–18.1) and rectosigmoid (OR 5.13, 4.90–5.37) tumours than phenotype 2, and phenotype 4 had lower odds of rectal tumours (OR 0.34, 0.33–0.35) (Fig 2).

**Fig 2.**
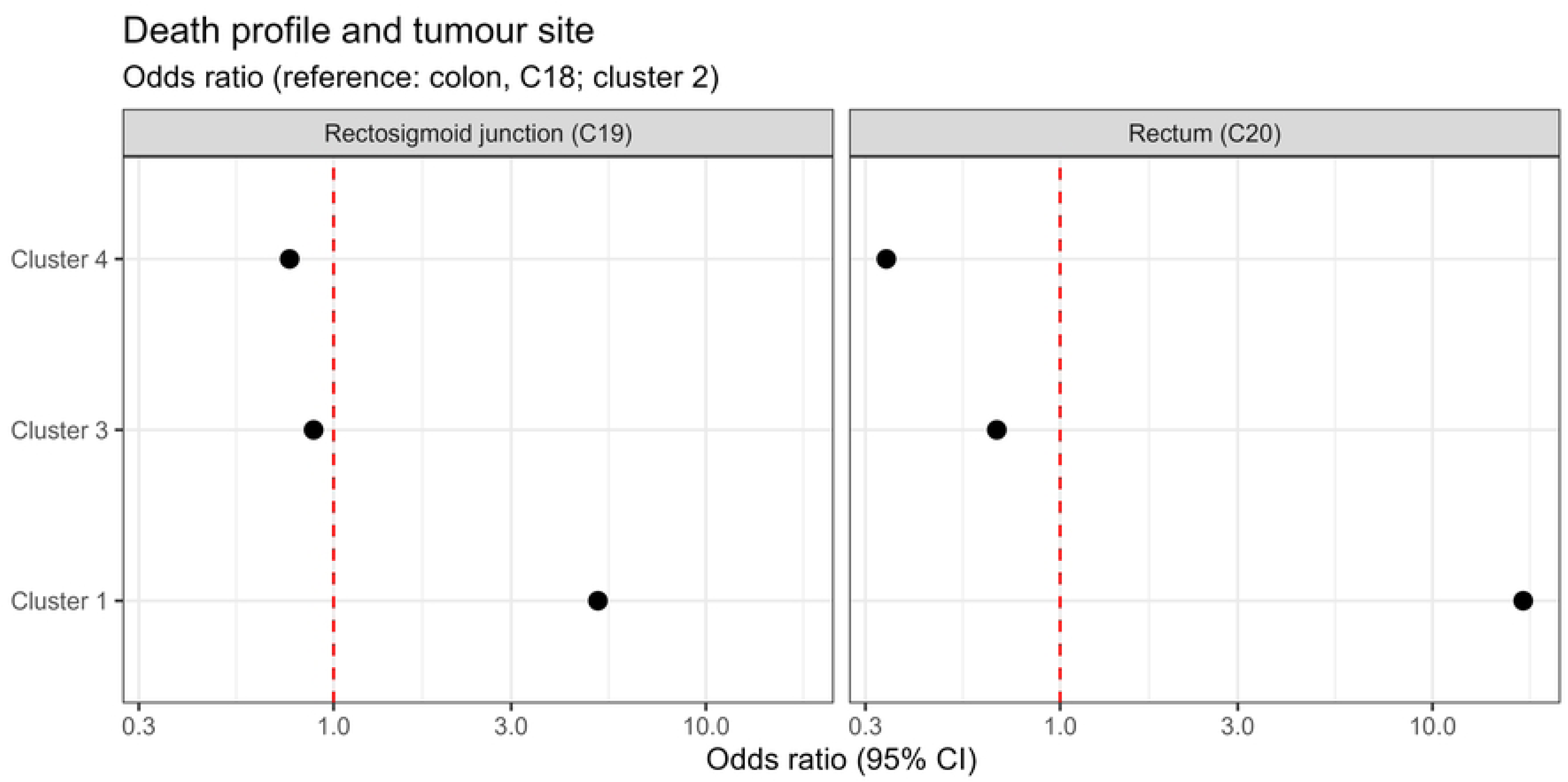
Odds ratios for tumour site by phenotype. Descriptive multinomial logistic regression with tumour site as the outcome (reference: colon, C18) and phenotype as the explanatory variable (reference: phenotype 2), adjusted for region and calendar year. Clusters 1, 3, and 4 correspond to phenotypes 1, 3, and 4. Points are odds ratios on a logarithmic scale; their 95% confidence intervals are narrower than the points. The dashed line marks an odds ratio of 1.

**Table 3.** Change in the composition of phenotypes over calendar time: multinomial logistic regression, Brazil, 2010–25.

| **Phenotype (*vs* phenotype 2, younger adults)** | **β for calendar year** | **SE** | **Odds ratio per year** | **95% CI** | **p value** |
|---|---|---|---|---|---|
| Phenotype 1: older men, rectal cancer | 0.0164 | 0.0014 | 1.017 | 1.014–1.019 | <0.001 |
| Phenotype 3: older women | –0.0043 | 0.0011 | 0.996 | 0.993–0.998 | <0.001 |
| Phenotype 4: men, colon cancer | 0.0105 | 0.0014 | 1.011 | 1.008–1.013 | <0.001 |

The model also included region and sex, which were clustering inputs; their coefficients are shown in S1 Table. SE = standard error; CI = confidence interval.

The random forest had an out-of-bag accuracy of 82.3% in the training set (n = 140,000) and an accuracy of 82.3% in the test set (n = 60,000; Table 4). In the test set, sensitivity was 87.3% for phenotype 2, 84.7% for phenotype 3, 80.6% for phenotype 1, and 77.0% for phenotype 4, and specificity ranged from 90.6% to 96.6%. Phenotypes 1 and 2 were almost never confused with each other, whereas phenotype 4 was most often misclassified as phenotype 1 or phenotype 3 (S4 Table). Age, sex, and anatomical site were the most important predictors, and race or skin colour and region contributed little (Fig 3).

**Fig 3.**
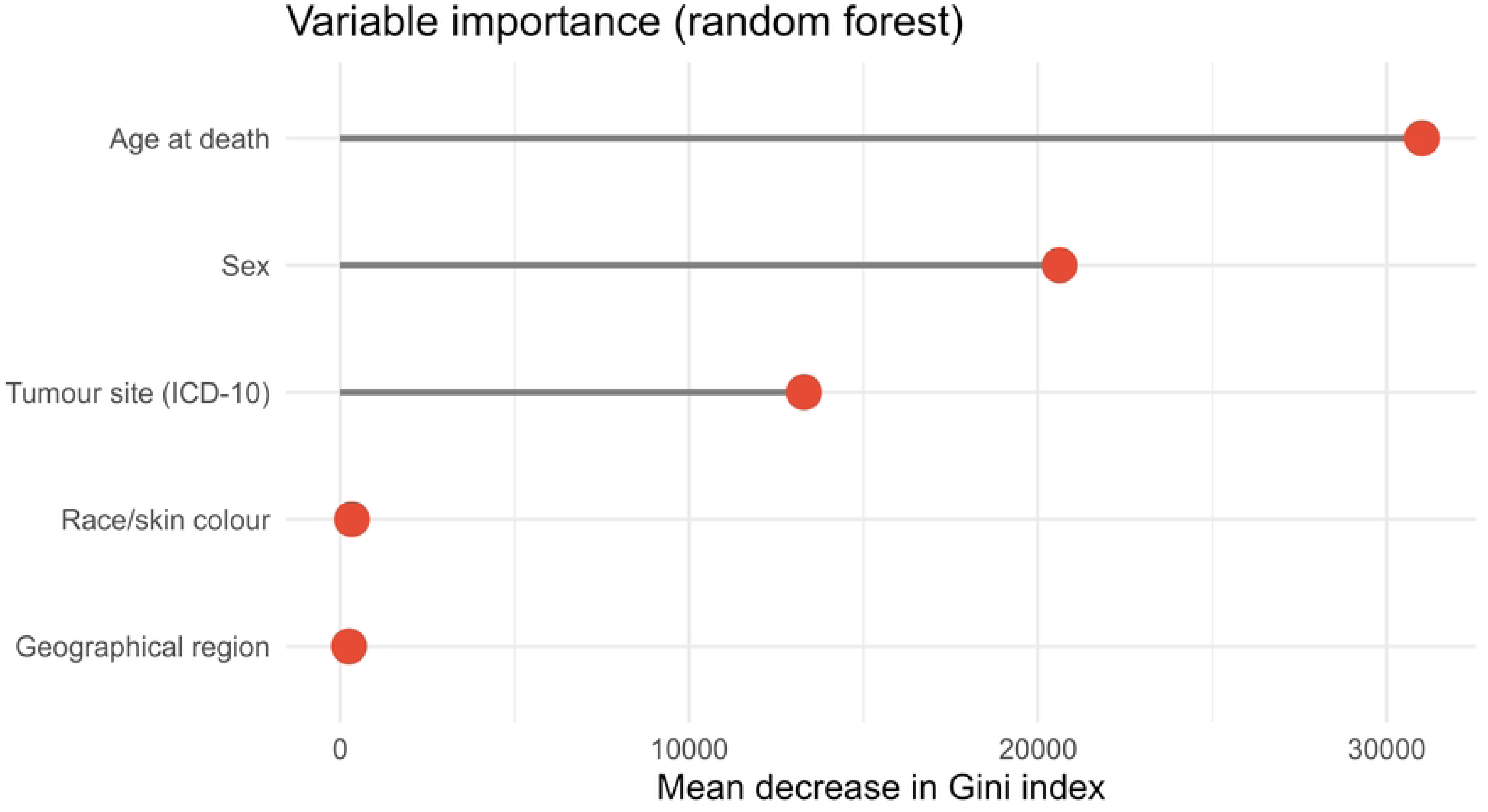
Importance of the predictors in the random forest classifier. Mean decrease in the Gini index for each predictor (500 trees; training set, n = 140,000).

**Table 4.** Performance of the random forest classifier in separating the phenotypes.

|  | **Phenotype 1** | **Phenotype 2** | **Phenotype 3** | **Phenotype 4** |
|---|---|---|---|---|
| Sensitivity | 80.6% | 87.3% | 84.7% | 77.0% |
| Specificity | 95.1% | 96.6% | 93.8% | 90.6% |
| Precision | 80.2% | 88.0% | 85.9% | 75.6% |
| F1 score | 80.4% | 87.6% | 85.3% | 76.3% |
| Balanced accuracy | 87.9% | 92.0% | 89.2% | 83.8% |

Metrics in the test set (30% of a random sample of 200,000 deaths; n = 60,000). Accuracy was 82.3% in the test set and 82.3% out of bag in the training set (n = 140,000). Predictors: age, sex, race or skin colour, region, and anatomical site.

The automatic selection procedure chose an ARIMA(0,1,0) model with drift, equivalent to a random walk with a linear trend. The estimated drift was 887.1 additional deaths a year (standard error 166.0), and the in-sample MAPE was 1.97%. The model projected 27,264 deaths in 2026 (95% prediction interval 25,960–28,568), rising to 30,813 (27,897–33,728) in 2030, 16.8% more than the 26,377 deaths recorded in 2025 (Table 5; Fig 4).

**Fig 4.**
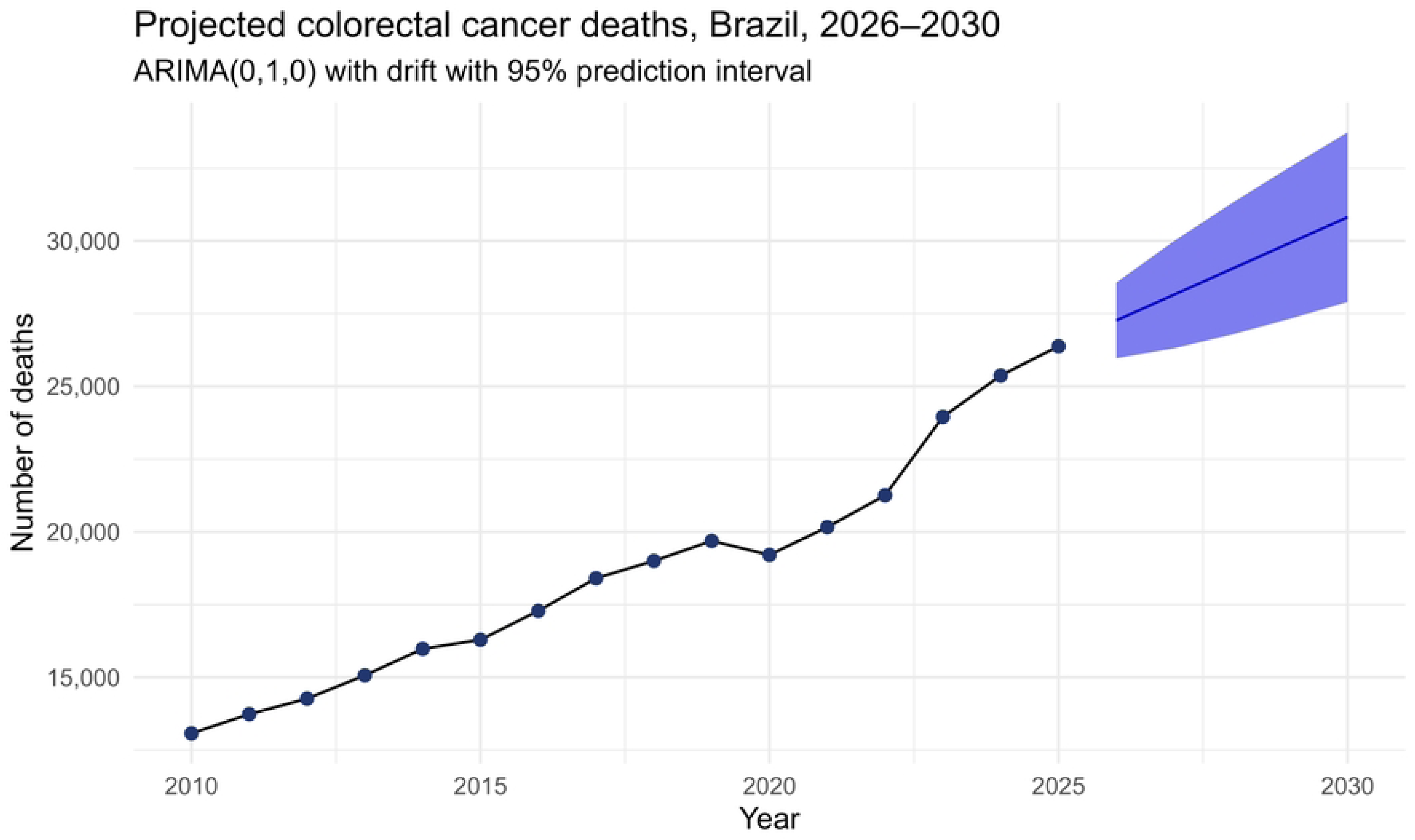
Observed and projected annual colorectal cancer deaths in Brazil, 2010–2030. Points are observed deaths (2025 provisional). The line shows the projection for 2026–2030 from an ARIMA(0,1,0) model with drift, and the shaded area its 95% prediction interval.

**Table 5.** Projected annual number of colorectal cancer deaths, Brazil, 2026–30 (ARIMA[0,1,0] with drift).

| **Year** | **Projected deaths** | **80% prediction interval** | **95% prediction interval** |
|---|---|---|---|
| 2026 | 27,264 | 26,411–28,117 | 25,960–28,568 |
| 2027 | 28,151 | 26,945–29,357 | 26,307–29,995 |
| 2028 | 29,038 | 27,562–30,515 | 26,780–31,297 |
| 2029 | 29,926 | 28,220–31,631 | 27,318–32,534 |
| 2030 | 30,813 | 28,906–32,719 | 27,897–33,728 |

Model fitted to annual deaths in 2010–25 (2025 provisional). Drift 887.1 deaths a year (SE 166.0); mean absolute percentage error 1.97%. Deaths recorded in 2025: 26,377. SE = standard error.

## Discussion

In this nationwide analysis of 299,101 deaths, the annual number of colorectal cancer deaths in Brazil doubled between 2010 and 2025, and a simple time-series model projected more than 30,000 deaths a year by 2030. A four-cluster k-prototypes solution summarised the deaths in profiles defined mainly by age, sex, and anatomical site: older men with rectal cancer, younger adults (mostly women), older women, and men with colon cancer. However, the clusters were weakly separated and unstable across subsamples, so they should be read as exploratory descriptions of the combinations of characteristics among those who die, not as distinct subgroups.

The low stability is itself a finding. Mean silhouette widths of about 0.1 and a mean ARI of about 0.3 indicate that, for these variables, colorectal cancer deaths form a continuum rather than well-separated groups, and different random subsets of the same data led to different partitions. The random forest accuracy above 80% does not contradict this: it shows that a given partition can be recovered from the variables used to build it, not that the partition would be found again. Age, sex, and anatomical site drove the partition, whereas race or skin colour and region contributed little (Fig 3).

Despite this, two features of the profiles are consistent with what is known about colorectal cancer and are relevant for services. The first is the younger group, in which 42% of deaths occurred before 50 years of age, below the usual starting age for screening. The international rise in early-onset colorectal cancer [9] suggests that this group may grow. The second is the concentration of rectal cancer deaths among older men. Rectal cancer requires neoadjuvant radiotherapy and specialised surgery, which are unevenly distributed in Brazil [7,8], and rectal tumours were proportionally more frequent among residents of the North and Northeast. Phenotype 3 combined the oldest ages, female sex, and low schooling, which is associated with lower awareness of symptoms and greater difficulty navigating referral pathways. Our data, however, do not allow us to attribute these patterns to specific mechanisms.

The gradual increase in the share of men, with both rectal and colon cancer, is consistent with population ageing and with the higher incidence of colorectal cancer in men at older ages [22]. The changes in phenotype composition were small, about 1–2% a year in relative odds, and, given the instability of the clusters, should be interpreted as shifts in the age, sex, and site profile of deaths rather than in the size of well-defined groups.

The ARIMA projection is consistent with the growth in mortality reported in previous Brazilian studies [4,5] and with a previous projection of continuing increases in colorectal cancer mortality in Brazil [4]. Its main value is practical: it gives health services an estimate of the number of deaths expected in the next few years. The model, however, extrapolates the past linear trend in counts and does not separate the effects of population growth, ageing, and changes in risk. It also cannot anticipate changes in screening or treatment, and its last observed year (2025) is based on provisional data.

### Strengths and limitations

This study includes all colorectal cancer deaths recorded in Brazil over 16 years and combines unsupervised and supervised machine learning with time-series modelling, using routinely available data and publicly available code. It also has important limitations.

First, the phenotypes are groups of deaths, not of patients at diagnosis. They describe who dies of colorectal cancer, not who develops it or who survives. Second, and most important, the clusters were unstable (mean ARI 0.31) and weakly separated (mean silhouette width about 0.1), and the choice of k = 4 rested on a modest elbow in the cost curve and on interpretability rather than on a clear optimum. The results of k-prototypes also depend on the weighting of continuous and categorical variables, which we estimated from the data, and on the scale of age, which was not standardised. Other solutions are possible, and the profiles should not be used to classify individuals. Third, the random forest and the multinomial model for anatomical site used variables that also defined the clusters. Their results show how the clusters were built, not their clinical or prognostic validity, which would require external data such as stage, treatment, and survival. For the same reason, the associations between phenotype, sex, and region in the multinomial model for time reflect how the clusters were built. Fourth, data from death certificates have known limitations: schooling was unknown in 15.7% of deaths, the surgery field was almost always blank, and the quality of cause-of-death certification varies between regions. Fifth, the ARIMA model was fitted to only 16 annual observations, including provisional data for 2025, and projects counts rather than rates.

### Implications

Even as exploratory descriptions, the profiles suggest three priorities for colorectal cancer control in Brazil. The first is attention to younger adults, including investigation of alarm symptoms below the screening age and consideration of the starting age for screening. The second is ensuring access to radiotherapy and specialised surgery for rectal cancer, whose deaths were concentrated among older men. The third is communication and navigation strategies adapted to older people with low schooling. Future studies should test whether more stable profiles emerge with other methods or additional variables, and should link mortality records with hospital and cancer registry data to test whether profiles differ in stage at diagnosis, treatment, and survival.

## Conclusions

The number of colorectal cancer deaths in Brazil doubled between 2010 and 2025 and, if the current trend continues, will exceed 30,000 a year by 2030. Unsupervised clustering summarised these deaths in profiles defined mainly by age, sex, and anatomical site, including a younger group and a group of older men with rectal cancer, but the profiles were not stable and should be regarded as exploratory. Planning of screening, diagnosis, and treatment should take into account the growing number of deaths and the age, sex, and anatomical site of the people who die.

## Data Availability

All source data are publicly available without restriction from the Brazilian Mortality Information System (SIM) of the Department of Informatics of the Brazilian Unified Health System (DATASUS), Ministry of Health of Brazil (https://datasus.saude.gov.br accessed via the R package microdatasus). Population estimates from the Brazilian Ministry of Health and municipal projections from the Federal University of Rio Grande do Norte were obtained via the R package brpop, and municipal boundaries from the Brazilian Institute of Geography and Statistics (IBGE) were obtained via the R package geobr. The minimal aggregated data set and the accompanying R analysis code underlying the findings of this study are publicly available in the Zenodo repository at https://doi.org/10.5281/zenodo.24311960.

doi:10.5281/zenodo.24311960

## Acknowledgments

The authors gratefully acknowledge Hospital Geral de Caxias do Sul and the Postgraduate Programme in Health Sciences (Programa de Pós-Graduação em Ciências da Saúde) at the University of Caxias do Sul (UCS) for their institutional support and contribution to this research.

## Supporting information

**S1 Checklist. RECORD checklist.** Reporting checklist for studies conducted using observational routinely collected health data.

**S1 Table. Multinomial logistic regression of phenotype membership on calendar year, region, and sex (full model).**

**S2 Table. Multinomial logistic regression of anatomical site on phenotype, region, and calendar year (full model).**

**S3 Table. Choice of the number of clusters and stability of the four-cluster solution.** Total within-cluster cost and mean silhouette width for k = 2 to 8, and adjusted Rand index for each of the 20 subsamples.

**S4 Table. Confusion matrices of the random forest classifier.** Out-of-bag (training set, n = 140,000) and test set (n = 60,000).

